# NULISA proteomics confirms *GBA1* rs3115534 as an African ancestry protein quantitative trait locus

**DOI:** 10.64898/2026.12.23.26371372

**Authors:** Pilar Álvarez Jerez, Mélise Edwards, Mary B. Makarious, Tainá M. Marques, Kristin Levine, Lara M. Lange, Oluwadamilola Omolara Ojo, Rahema Mohammad, Huw R. Morris, Andrew B. Singleton, Hampton L. Leonard, Richard Walker, Kendall Van Keuren-Jensen, Henry Houlden, Nicholas J. Ashton, Cornelis Blauwendraat, Njideka U. Okubadejo, Global Parkinson’s Genetics Program (GP2)

**Affiliations:** Global Parkinson’s Genetics Program (GP2), Chevy Chase, MD, USA; DataTecnica, Washington, DC, USA; Banner Sun Health Research Institute, Banner Alzheimer’s Institute, Sun City, AZ, USA; Department of Neurology, University Medical Center Hamburg-Eppendorf, Hamburg, Germany; Faculty of Clinical Sciences, College of Medicine, University of Lagos, Lagos State, Nigeria; Department of Neuromuscular Diseases, UCL Queen Square Institute of Neurology, University College London, London, UK; UK Dementia Research Institute Parkinson’s Research Centre, UCL, London, UK; Department of Clinical and Movement Neurosciences, Queen Square Institute of Neurology, University College London, London, UK; University College London Movement Disorders Centre, University College London, London, UK; Aligning Science Across Parkinson’s Collaborative Research Network, Chevy Chase, MD, USA; The Neurogenetics Coalition, Gaithersburg, MD, USA; Population Health Sciences Institute, Newcastle University, Newcastle upon Tyne, England; Bioinnovation and Genome Sciences Division, Translational Genomics Research Institute, Phoenix, AZ, USA; Arizona State University, Tempe, AZ, USA; Department of Psychiatry and Neurochemistry, Institute of Neuroscience and Physiology, The Sahlgrenska Academy, University of Gothenburg, Mölndal, Sweden; King’s College London, Institute of Psychiatry, Psychology and Neuroscience, London, UK; Coalition for Aligning Science, Chevy Chase, MD, USA

## Abstract

The *GBA1* non-coding variant rs3115534-G was recently identified as a remarkably frequent Parkinson’s disease (PD) risk factor specific to African and African-admixed populations. While previous work showed that this variant disrupts an intronic branchpoint, leading to aberrant splicing and reduced protein levels, the extent of protein loss remains unquantified. We used the ultra-sensitive NULISA™ (NUcleic acid-Linked Immuno-Sandwich Assay) proteomic platform to determine how rs3115534 affects glucocerebrosidase (GCase) protein levels. We analyzed plasma samples from three cohorts from Nigeria, including 172 individuals with PD and related disorders and 783 controls, and performed protein quantitative trait locus (pQTL) analysis to evaluate the association between rs3115534 genotype and GCase levels. Each rs3115534-G allele was associated with lower plasma GCase (β = −0.187 log_2_ NPQ per G allele, 95% CI −0.232 to −0.141, p = 5.13 × 10^-16^; N = 955), corresponding to a 12.1% reduction per allele (95% CI 9.3–14.8%). The association was observed in each of three independent cohorts and was robust to the exclusion of outlying values, confirming rs3115534 as a pQTL for GCase. In addition, the estimated reduction in GCase protein is consistent with a link between lower GCase levels and increased disease risk.

## Introduction

Parkinson’s disease (PD) is a complex neurodegenerative disorder characterized by the progressive loss of dopaminergic neurons. To date, a range of variation in the *GBA1* gene, which encodes the lysosomal enzyme glucocerebrosidase (GCase), represents a common genetic risk factor for PD ^1–3^. Historically, research into *GBA1*-linked PD has focused heavily on classic coding variants (such as p.N409S and p.L483P) that directly alter the enzyme’s structure and function, and which cause the autosomal recessive lysosomal storage disorder Gaucher disease (GD). While not sufficient to cause GD in the single heterozygous state, carrying these variants elevates PD risk in heterozygotes ^3,4^. Furthermore, other variants, such as p.E365K ^5,6^ and p.T408M ^6–8^, are not sufficient to cause GD, but do confer a modest risk for developing PD. However, because PD genetic studies have been characterized by a severe underrepresentation of non-European populations, our understanding of *GBA1* variation has remained incomplete ^9^.

Recent investigations across diverse populations, including previously underrepresented ancestries, have begun to reveal substantial differences in the genetic spectrum of *GBA1*, including the identification of population-enriched variants such as the p.K237E variant in Colombia ^10^ and the p.L483R variant in South Asia ^11^. In addition, the largest genome-wide association study (GWAS) of PD in African and African-admixed populations recently identified a novel, ancestry-specific risk signal at the *GBA1* locus ^12^, which was subsequently confirmed ^13^. The lead variant, rs3115534-G, is carried by approximately 50% of West African PD cases and confers a dose-dependent increase in disease risk (odds ratio [OR] per G allele = 1.58, 95% CI 1.37–1.80, p = 2.40 × 10^-14^)^12^. Notably, this variant is almost entirely absent in European and Asian populations. Unlike the well-established coding variants classically associated with *GBA1*, rs3115534 is a non-coding, intronic variant, indicating a fundamentally different mechanism of pathogenesis. Notably, similar to p.E365K and p.T408M, this variant does not cause GD in the homozygous state.

A functional follow-up study mapped the mechanism of this variant, revealing that the rs3115534-G allele disrupts an essential intronic branchpoint ^14^. This disruption leads to aberrant RNA splicing, specifically, retention of part or all of intron 8, which appears to produce a truncated, non-functional GCase enzyme.

While the transcriptomic consequences (eQTLs and splicing QTLs) of rs3115534 are now clearly understood, fully establishing its effect size on protein levels is critical for biomarker development and therapeutic target engagement. Previous broad proteomic screens provided initial evidence linking this variant to altered protein expression. One study ^15^ originally identified rs3115534 as a blood protein quantitative trait locus (pQTL), associating the G risk allele with decreased *GBA1* protein levels. Building on this, a second study ^14^ replicated these blood pQTL results by using whole-genome sequencing and plasma proteomics data from the UK Biobank, confirming a strong population-level association between the rs3115534-G genotype and reduced GCase.

While these foundational studies established a critical link between genotype and protein expression, more accurate characterization of protein reduction in the specific clinical cohorts most affected by the variant requires highly sensitive, targeted assays. In this study, we leveraged the ultra-sensitive NULISA (NUcleic acid-Linked Immuno-Sandwich Assay) proteomic platform to directly analyze plasma biofluids from African-ancestry study participants.

## Methods

### Study Cohorts

The study utilized clinical data and plasma samples from individuals of African ancestry from Nigeria, including both individuals with PD and related disorders and healthy controls (Figure 1). Genomic DNA was previously genotyped, and quality control was performed as described below.

**Figure 1:**
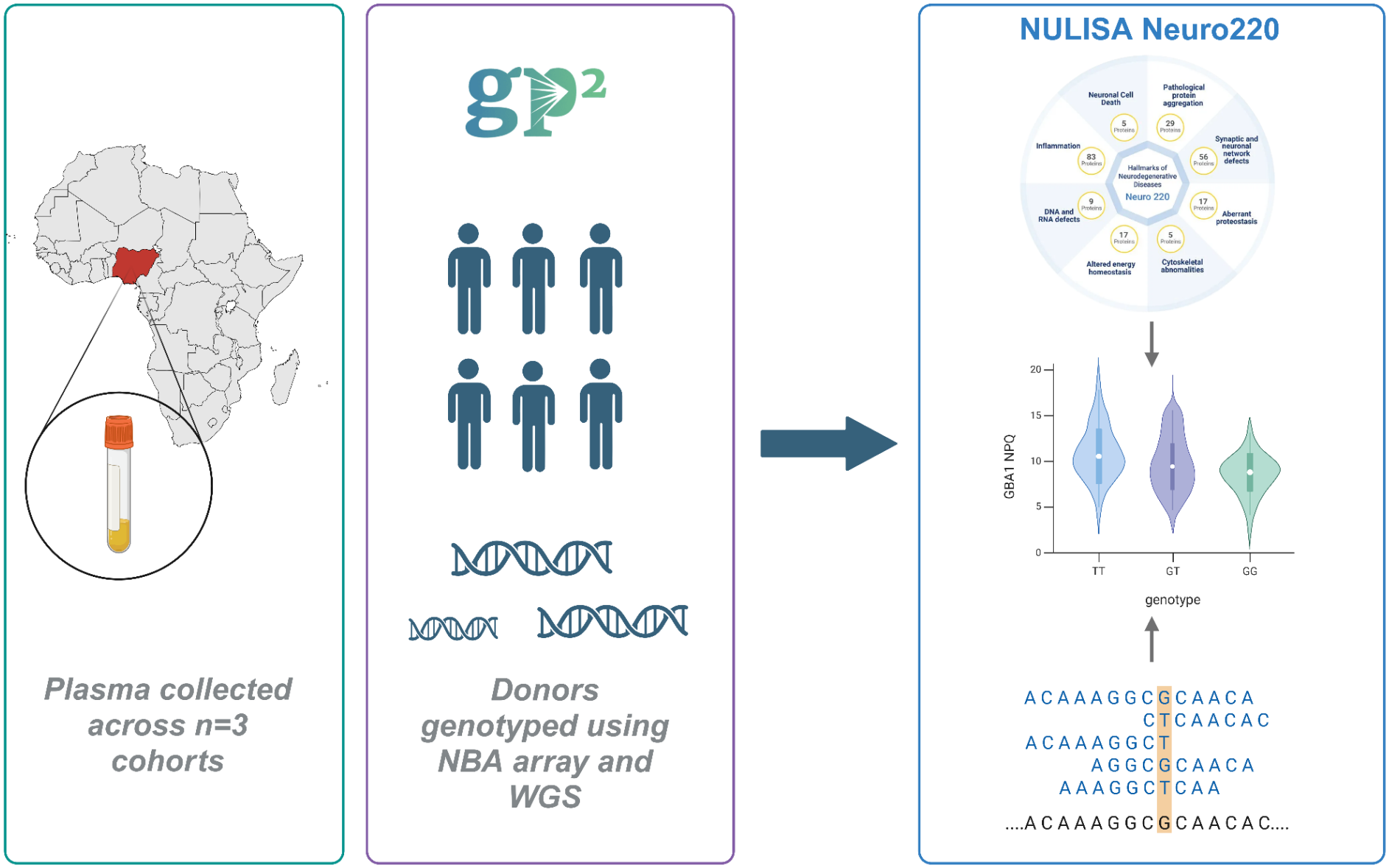
Workflow overview. Schematic overview of the study design integrating genomic and targeted proteomic profiling across three African cohorts (Nigeria-PD, TraPCAf, and IPDGCAF-NG). Plasma samples were collected from participants, and donor DNA was genotyped through the Global Parkinson’s Genetics Program (GP2) using the Illumina Neuro Booster Array (NBA) and whole-genome sequencing (WGS) to characterize genetic variation, including the *GBA1* rs3115534 variant. Multiplexed targeted proteomic quantification was performed using the NULISA Neuro220 panel. Normalized Protein Quantification (NPQ) values for GCase (GBA1) were integrated with rs3115534 genotype calls (TT, GT, GG) to evaluate protein quantitative trait locus (pQTL) associations. Figure created with BioRender.com. NULISA Neuro220 panel from Alamar Biosciences Data Sheet (https://alamarbio.com/support-center/file/7b77214d-afca-4048-93c8-f540a5a1befc/Data-Sheet-NULISAseq-Neuro-220-Panel.pdf/).

Three cohorts participating in GP2 were included, all of Nigerian ancestry and collected at the College of Medicine, University of Lagos research site. The first is Nigeria-PD, from which proteomic data were generated for 736 individuals (33 PD cases, 2 dementia with Lewy Bodies (DLB) cases, 1 multiple system atrophy (MSA) case, and 700 controls). The second cohort is TraPCAf ^16^, from which proteomic data were generated for 395 individuals (95 PD cases and 300 controls). The third cohort is IPDGCAF-NG, from which proteomic data were generated for 122 individuals (80 PD cases and 42 controls). All cohorts recruited to GP2 underwent a thorough review of the consent forms, ensuring that each contributing study abides by the ethics guidelines set by their institutional review boards and that all participants gave informed consent for inclusion in both their initial cohorts and subsequent studies within local legal constraints.

### Genotyping and Variant Calling

Participant genotypes for the *GBA1* rs3115534 variant, chr1:155235878:G:T (GRCh38), NM_000157.4:c.1225-34C>A, were obtained using NeuroBooster Array (NBA) genotyping data. NBA data were generated on the Illumina NeuroBooster Array (v1.0; Illumina, San Diego, CA, USA), which contains 1,914,935 backbone variants and 96,517 custom variants ^17^. Raw genotypes were processed with GenoTools ^18^ (https://github.com/GP2code/GenoTools). Samples were excluded for call rate <95%, sex discordance, excess heterozygosity (|F|>0.25), or kinship >0.088. Variants were excluded for HWE P<1E-4 in controls or for differential missingness by case-control status or haplotype (P≤1E-4). Phased data were imputed on the TOPMed Imputation Server with the TOPMed r3 panel ^19^, and variants with R^2^ ≥0.3 were kept. Because TOPMed r3 does not impute rs3115534, chromosome 1 was also imputed in the AAC and AFR datasets on the Michigan Imputation Server using the high-coverage (30x) 1000 Genomes Phase 3 panel ^20^. The rs3115534 genotypes were then merged back into the TOPMed-imputed files.

Whole-genome sequencing (WGS) data was used to extract additional genotypes such as APOE for further quality control (described later). For WGS, reads were aligned to the hg38 reference genome, and single-sample small-variant calling was performed using Illumina DRAGEN v4.4.7 ^21^. Samples were excluded before joint calling if their reported and genetically inferred sex were discordant, if there was evidence of contamination, or if mean sequencing coverage was <15x. Small variants were then jointly aggregated across the GP2 cohort with the DRAGEN Iterative gVCF Genotyper (IGG) pipeline v4.6.0 ^21^.

For both NBA and WGS samples, genetic ancestry was assigned with GenoTools. GenoTools uses a linear support vector machine trained on UMAP-transformed principal components from a reference panel of 4,508 individuals across 10 populations, drawn from the 1000 Genomes Project, the Human Genome Diversity Project and an Ashkenazi Jewish dataset ^22–24^. The model reached >0.95 balanced accuracy in 5-fold cross-validation. All included samples were of African ancestry, except for three in Nigeria-PD that were labeled as African admixed and were excluded.

After merging with available genetic data, we were left with 219 TraPCAf individuals. Of these, 68 were PD cases, and 151 were controls, with an average age of 58.9 ± 8.0 years across the whole cohort. For IPDGCAF-NG, we were left with 111 individuals, of which 79 were PD cases and 32 were controls, with an average age of 60.1 ± 8.3 years for the whole cohort. Lastly, for Nigeria-PD, we were left with 636 total samples, including 32 PD cases, 2 DLB cases, 1 MSA case, and 601 controls. The average age is 60.6 ± 8.2 for the whole cohort. The missing samples come are due to a lack of genotyping data in GP2 Release 13. For a full breakdown of demographics, please see Supplementary Table 1.

To identify individuals carrying additional disease-associated coding variants in *GBA1*, we screened the GP2-generated carrier reports from GP2 Data Release 13 (DOI 10.5281/zenodo.24689857). These reports were generated using variant calls derived from whole-genome sequencing (WGS; DRAGEN pipeline) and NeuroBooster Array (NBA) genotyping data (GenomeStudio with custom cluster files). Only high-confidence calls were included, comprising WGS-derived variant calls, WGS-validated NBA calls, and NBA calls with ≥80% concordance with WGS across the entire GP2 dataset. Disease-associated variants were identified through systematic curation using ClinVar (https://www.ncbi.nlm.nih.gov/clinvar/), the Human Gene Mutation Database (HGMD; https://www.hgmd.cf.ac.uk/), the Movement Disorder Society Genetic Mutation Database (MDSGene; https://www.mdsgene.org/), and PD GENEration ^25,26^, requiring a disease-associated classification from either one manually curated resource (i.e., MDSGene or PD GENEration) or two other independent sources (i.e., ClinVar and HGMD).

### NULISA Proteomic Assay

To achieve high-sensitivity quantification of GCase and PD-related network proteins, we used the NULISA platform with the Neuro220 panel, measuring 220 protein targets relevant to neurodegenerative diseases. Samples were thawed and centrifuged at 2,200 g for 10 minutes, and 25 μL of supernatant was plated in a 96-well format. Immunocomplex formation with paired oligonucleotide-conjugated antibodies, capture on oligo-dT beads, release, secondary capture on streptavidin beads, and ligation were performed on an automated Alamar ARGO HT system. The resulting library of DNA reporters, carrying target-specific and sample-specific molecular identifiers, was pooled, amplified by PCR, purified, and sequenced on an Element AVITI system. For a sample protocol please see dx.doi.org/10.17504/protocols.io.2bvjrokn5lk5/v1.

Each plate carried three sample control replicates (pooled plasma), three inter-plate control replicates (an independent plasma pool), and four negative control replicates (assay buffer). Counts were first normalized to each well’s internal control, then to target-specific inter-plate control medians, rescaled, incremented by 1, and log_2_-transformed to yield NULISA Protein Quantification (NPQ) units. We derived plate-specific limits of detection as the mean plus four standard deviations of the unlogged negative control values. Per Alamar, a sample is flagged when it fails any of four criteria: detectability below 90% for plasma, internal control counts outside ±40% of the plate median, fewer than 1,000 internal control reads, or fewer than 500,000 total reads ^27^. Dilution linearity for the GBA1 assay was assessed using pooled plasma by Alamar Biosciences. Dilutions up to 40x were tested with 6 replicates for each condition. The data demonstrate the high sensitivity and linearity of the assay with R^2^ = 0.990 (Supplementary Figure 1).

### Statistical and pQTL Analysis

To check for technical batch effects, plate randomization was systematically verified prior to downstream analyses. To do this, we evaluated the distribution of key demographic and clinical covariates, clinical diagnosis, biological sex, and age, across the experimental assay plates. We assessed categorical covariates (diagnosis and biological sex) for uniform distribution across plates using Pearson’s chi-square tests of independence. We evaluated variance in the continuous covariate (age) across plates using a one-way analysis of variance (ANOVA). We performed these randomization checks on the three cohorts.

Plate randomization checks for the TraPCAf cohort did not show any direct association between plate and diagnosis (p= 0.186), although significant associations were observed for age (p= 0.005) and sex (p= 2.59 × 10^-6^). In the IPDGCAF-NG cohort, no significant associations were detected for any of the three: age (p= 0.650), sex (p= 0.696), or diagnosis (p= 0.271). For Nigeria-PD, all three characteristics were associated with plate: age (p= 5.98 × 10^-13^), sex (p= 1.65 × 10^-6^), and diagnosis (p= 4.25 × 10^-44^) (Supplementary Figure 2). The association between diagnosis and plate assignment in Nigeria-PD reflected the uneven distribution of cases and controls across plates in this predominantly control cohort. To account for potential technical and demographic sources of variation, assay plate, age, and sex were included as covariates in all cohort-specific pQTL analyses.

We then assessed randomization of the rs3115534 genotype of interest across plates using Pearson’s chi-square test of independence. No significant associations were detected in any of the three cohorts (TraPCAf p= 0.450, IPDGCAF-NG p= 0.192, Nigeria-PD p= 0.356), confirming proper genetic randomization (Supplementary Figure 3).

For additional quality control, we extracted the *APOE* genotype for each sample from WGS data where available and NBA otherwise, from GP2 release 13 and checked NULISA’s APOE4 marker, which clusters samples based on the presence of the *APOE* e4 allele. Any sample that was discordant between genotyping and APOE4 quantity was removed from the statistical analysis. After APOE4 checks, we had no discordant samples for the TraPCAf cohort, 6 discordant genotypes for IPDGCAF-NG, and 1 discordant genotype for Nigeria-PD (Supplementary Figure 4). Additionally, we excluded 4 IPDGCAF-NG participants with missing age.

To assess the association between the *GBA1* rs3115534 variant and GCase protein expression, we performed a multivariable ordinary least squares (OLS) linear regression. The dependent variable was the normalized protein quantification (NPQ) of GBA1. The primary predictor was the rs3115534 genotype, recoded based on the number of risk alleles (0, 1, or 2). To account for potential demographic and technical confounders, we adjusted the model for age, biological sex, and assay plate. We conducted all regression analyses using the statsmodels library in Python v3.10.12 ^28^. We then plotted the samples using the Python v3.10.12 seaborn v0.13.2 package ^29^. As a secondary analysis, rs3115534 genotype was modelled as a categorical variable (TT as reference), with the same covariates, to estimate the GT vs TT and GG vs TT differences.

To combine the association of the *GBA1* rs3115534 variant with GCase protein abundance across the TraPCAf, IPDGCAF-NG, and Nigeria-PD cohorts, we conducted an inverse-variance-weighted fixed-effects meta-analysis in Python v3.10.12 using NumPy v2.2.6 ^30^ and SciPy v1.15.3 ^31^. We took the effect sizes (β) and standard errors (SE) for rs3115534 from each cohort’s linear regression (adjusted for age, sex, and assay plate). Each cohort’s β was weighted by the inverse of its variance (1/SE^2^), assuming the same underlying effect in all cohorts. The pooled SE was calculated as the square root of the inverse of the sum of the weights. We divided the pooled β by its SE to obtain a Z-score and derived a two-tailed p-value from the standard normal distribution. We assessed heterogeneity between cohorts using Cochran’s Q and the I^2^ statistic. Because heterogeneity was present, we also report a DerSimonian–Laird random-effects estimate. Because NPQ values are on a log_2_ scale, we converted pooled β values and their 95% CIs to percent change in GCase per risk allele as (2^β − 1) × 100. The forest plot was generated with Matplotlib v3.10.9 ^32^.

To assess whether extreme values influenced the results, we repeated the cohort-specific analyses after excluding samples whose GCase level was far from the value predicted by the model (studentized residual beyond ±3).

Additionally, we examined the relationship between GCase abundance and demographic covariates, regardless of rs3115534 carrier status, using linear regression. For age, we included sex and plate as covariates. For sex, we included age and plate as covariates. All analyses and figures were generated using Python statsmodels v0.15.0 ^33^, scipy.stats v1.15.3 ^31^, seaborn v0.13.2 ^29^, and matplotlib v3.10.9 ^32^.

## Results

### High-Sensitivity Protein Quantification of GCase using NULISA

Using the NULISA assay, we successfully detected and quantified GCase across the three cohorts. GCase was detected above the plate-specific limit of detection in 95.8% of analysed plasma samples (100% in TraPCAf and IPDGCAF-NG, and 93.7% in Nigeria-PD). Mean intra-plate CV was 5.5% (TraPCAf), 6.9% (IPDGCAF-NG) and 5.3% (Nigeria-PD), ranging from 2.4% to 9.8% across individual plates. Inter-plate CV was 6.3%, 3.5% and 4.9%, respectively.

We included three cohorts: TraPCAf, IPDGCAF-NG, and Nigeria-PD, all of which were collected in West Africa. After QC, the combined cohorts included 169 PD cases, 3 other Parkinsonism cases, and 783 controls. Specifically, TraPCAf consisted of 68 PD cases and 151 controls. Of these, 119 individuals are male, and 100 are female. The average age is 58.9 ± 8.0 for the whole cohort. The IPDGCAF-NG cohort had 70 PD cases and 31 controls. Of these, 78 individuals are male, and 23 are female. The average age is 60.2 ± 8.1 for the whole cohort. The Nigeria-PD cohort consisted of 31 PD cases, 2 DLB cases, 1 MSA case, and 601 controls. Of these, 270 individuals are male, and 365 are female. The average age for the cohort was 60.6 ± 8.2. For a full breakdown of demographics post-QC, please see Supplementary Table 1. After examining the relationship between the NULISA GBA1 NPQ and demographic factors, we found no significant relationship with age (Supplementary Figure 5) or sex (Supplementary Figure 6) across any cohort.

For all cohorts, participants were stratified by genotype into homozygous reference (TT), heterozygous carriers (GT), and homozygous risk (GG). For TraPCAf, 93 samples were homozygous non-risk (TT), 100 were heterozygous (GT), and 26 were homozygous risk (GG). For IPDGCAF-NG, 28 samples are homozygous non-risk (TT), 51 are heterozygous (GT), and 22 are homozygous risk (GG). For Nigeria-PD, 355 samples are homozygous non-risk (TT), 230 are heterozygous (GT), and 50 are homozygous risk (GG). Of note, none of the homozygotes across the cohorts showed clinically recognized features of Gaucher disease, including cytopenias or organomegaly.

### rs3115534 Acts as a Robust pQTL for GCase levels

Our primary pQTL analysis revealed a significant association between the rs3115534 genotype and protein expression levels. Consistent with the aberrant splicing mechanism proposed in our prior study ^14^, each rs3115534-G allele was associated with lower plasma GCase in all three cohorts (additive model: TraPCAf β = −0.162 log_2_ NPQ per G allele, 95% CI −0.231 to −0.093, p = 7.61 × 10^-6^, N = 219; IPDGCAF-NG β = −0.504, 95% CI −0.746 to −0.262, p = 9.21 × 10^-5^, N = 101; Nigeria-PD β = −0.185, 95% CI −0.247 to −0.124, p = 5.16 × 10^-9^, N = 635; Figure 2). In a model treating genotype as a category, GG homozygotes had lower GCase than TT homozygotes in every cohort (TraPCAf β = −0.257, p = 1.07 × 10^-3^; IPDGCAF-NG β = −0.986, p = 1.33 × 10^-4^; Nigeria-PD β = −0.314, p = 4.10 × 10^-5^). GT heterozygotes were also lower than TT (β = −0.236, −0.673 and −0.223; all p < 10^-3^). In IPDGCAF-NG and Nigeria-PD, heterozygotes showed an intermediate reduction relative to GG homozygotes, whereas in TraPCAf the GT and GG estimates were similar (Supplementary Table 2).

**Figure 2:**
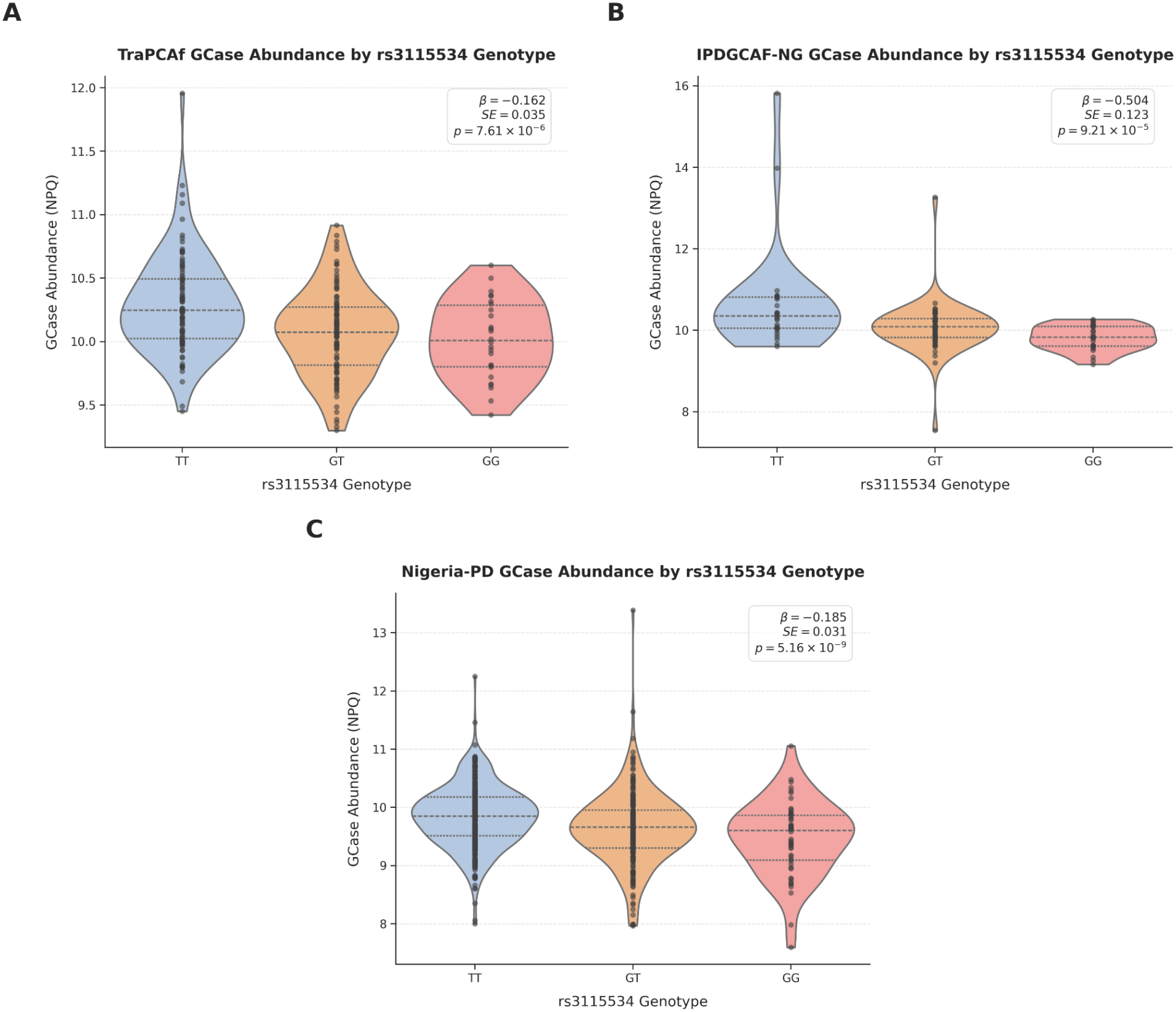
rs3115534 pQTL for GCase across cohorts. Violin plots displaying Normalized Protein Quantification (NPQ) of GCase (GBA1) stratified by the *GBA1* rs3115534 genotype (TT = non-risk homozygotes, GT = heterozygotes, GG = risk homozygotes) across three independent cohorts: (A) TraPCAf (p= 7.61 × 10^-6^, β = -0.162, SE = 0.035), (B) IPDGCAF-NG (p= 9.21 × 10^-5^, β = -0.504, SE = 0.123), and (C) Nigeria-PD (p= 5.16 × 10^-9^, β = -0.185, SE = 0.031). The horizontal dashed and dotted lines denote the median and interquartile range (25th and 75th percentiles), respectively.

In a fixed-effects meta-analysis of the three cohorts, each rs3115534-G allele was associated with lower GCase (β = −0.187 log_2_ NPQ, 95% CI −0.232 to −0.141, p = 5.13 × 10^-16^; Figure 3). This corresponds to a 12.1% reduction in GCase per allele (95% CI 9.3–14.8%). The direction of effect was consistent across cohorts, but its size varied (Cochran’s Q = 7.10, df = 2, p = 0.029; I^2^= 72%), mainly because of the larger estimate in IPDGCAF-NG. A random-effects model gave a similar result (β = −0.218, 95% CI −0.320 to −0.116, p = 2.83 × 10^−5^; 14.0% reduction per allele, 95% CI 7.7–19.9%). With IPDGCAF-NG excluded, the remaining two cohorts showed no heterogeneity (Q = 0.25, p = 0.62; I^2^ = 0%), and the pooled reduction was 11.4% per allele (95% CI 8.6–14.2%).

**Figure 3:**
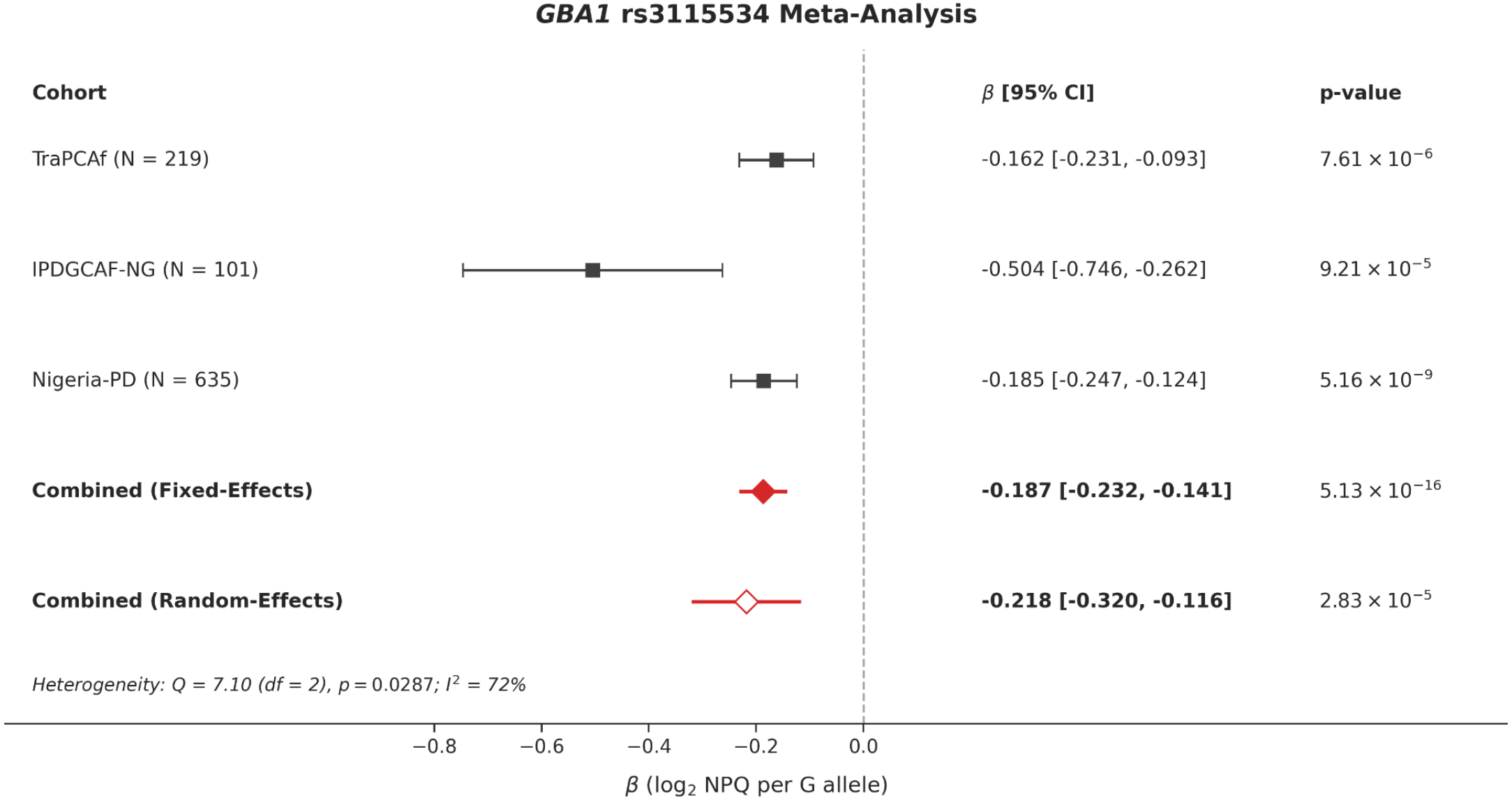
Meta-analysis of the association between *GBA1* rs3115534 and plasma GCase. Forest plot of cohort-specific and pooled estimates of the effect of the rs3115534-G allele on GCase NPQ. Black squares show β (change in log_2_ NPQ per G allele) for TraPCAf (N = 219), IPDGCAF-NG (N = 101) and Nigeria-PD (N = 635), with horizontal lines indicating 95% confidence intervals (CI). Cohort estimates were derived from linear regression models adjusted for age, sex, and assay plate. The filled red diamond shows the pooled fixed-effects (inverse-variance weighted) estimate (β = −0.187, 95% CI −0.232 to −0.141; p = 5.13 × 10^-16^), corresponding to a 12.1% reduction in GCase per G allele. The open red diamond shows the DerSimonian–Laird random-effects estimate (β = −0.218, 95% CI −0.320 to −0.116; p = 2.83 × 10^-5^). Heterogeneity between cohorts: Cochran’s Q = 7.10 (df = 2), p = 0.029; I^2^ = 72%. The vertical dashed line indicates no effect (β = 0).

### Sensitivity Analysis

A small number of samples had outlying GCase levels (Figure 2B), although all passed NULISA sample QC. To test whether these samples influenced the results, we repeated the analysis after excluding them (1 TraPCAf, 4 IPDGCAF-NG and 4 Nigeria-PD samples). This reduced the IPDGCAF-NG estimate (β = −0.281 vs −0.504), but the association remained significant (p = 6.27 × 10^-7^). Estimates in the other two cohorts were essentially unchanged. The pooled reduction in GCase per allele was the same as in the main analysis (12.1%, 95% CI 9.7–14.5%; p = 2.42 × 10^-20^), and variation between cohorts was lower (I^2^ = 54% vs 72%; Supplementary Table 3).

### Effect of secondary *GBA1* coding variants

We also checked whether any of our samples had other known *GBA1* coding variants. After reviewing all high-confidence variant calls, eight samples were found to have a *GBA1* coding variant: 4 for TraPCAf, 1 for IPDGCAF-NG, 3 for Nigeria-PD (Table 1).

**Table 1:**
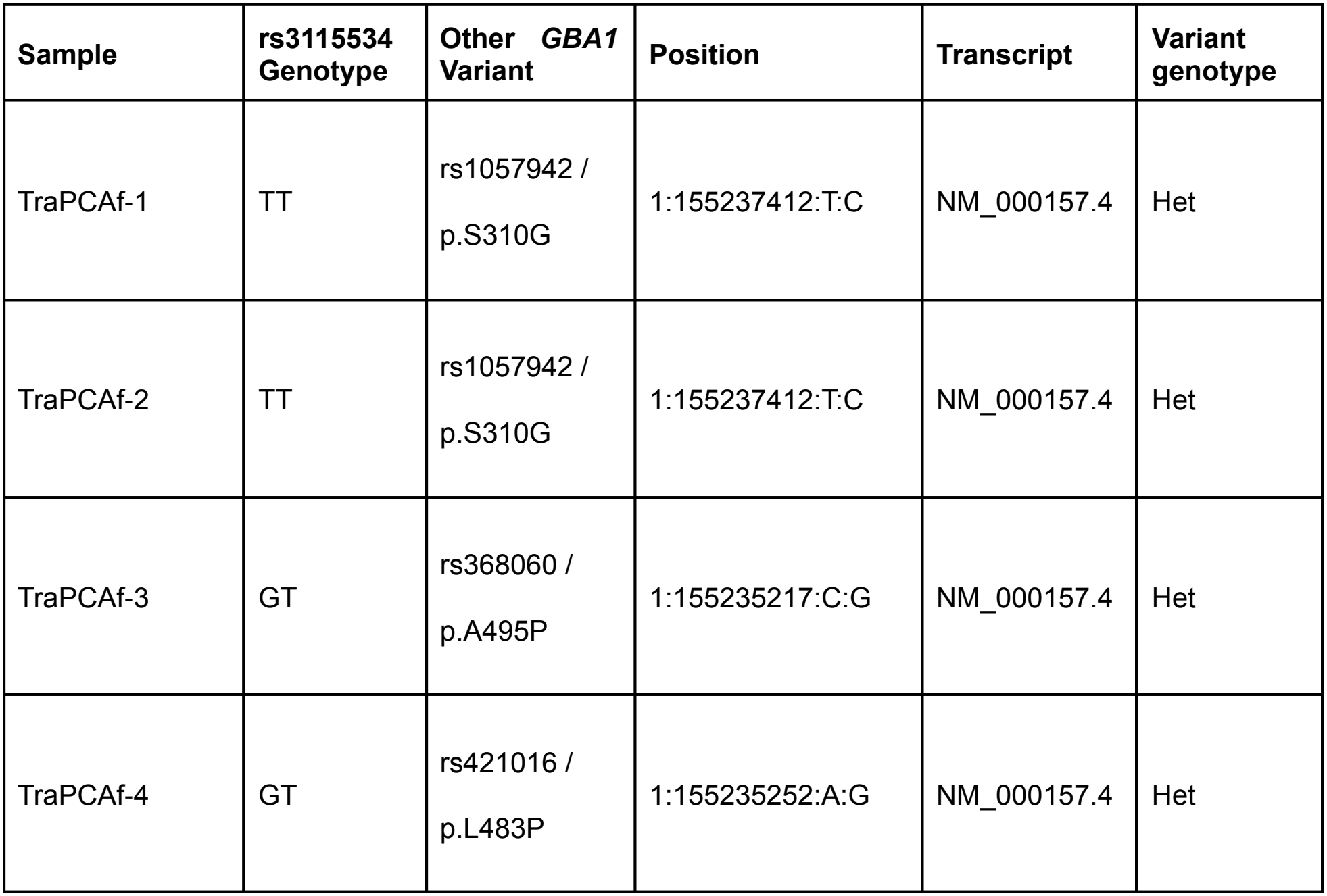
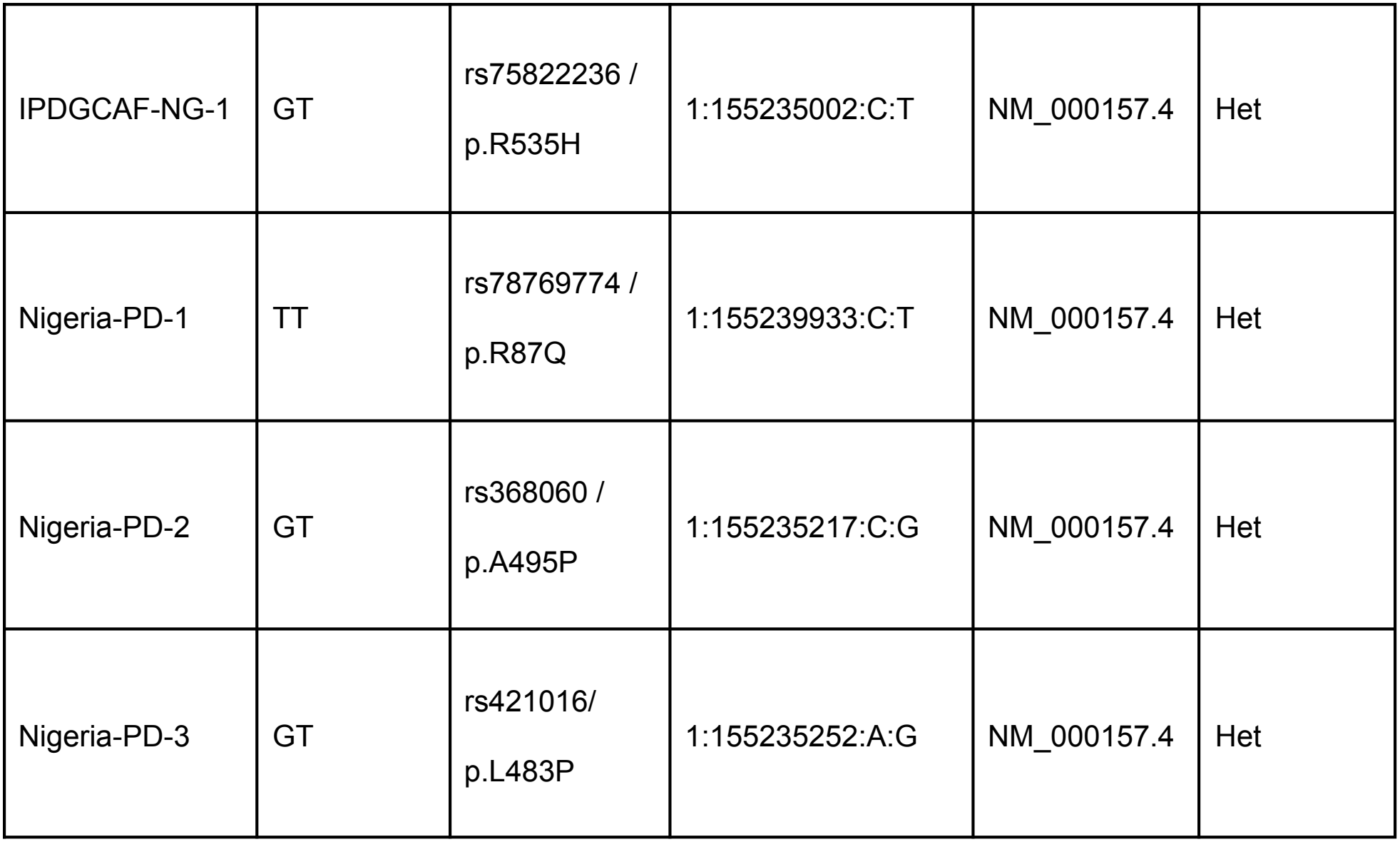
Overview of disease-associated coding *GBA1* variants across all cohorts in GRCh38.

| **Sample** | **rs3115534 Genotype** | **Other *GBA1* Variant** | **Position** | **Transcript** | **Variant genotype** |
|---|---|---|---|---|---|
| TraPCAf-1 | TT | rs1057942 /<br>p.S310G | 1:155237412:T:C | NM_000157.4 | Het |
| TraPCAf-2 | TT | rs1057942 /<br>p.S310G | 1:155237412:T:C | NM_000157.4 | Het |
| TraPCAf-3 | GT | rs368060 /<br>p.A495P | 1:155235217:C:G | NM_000157.4 | Het |
| TraPCAf-4 | GT | rs421016 /<br>p.L483P | 1:155235252:A:G | NM_000157.4 | Het |
| IPDGCAF-NG-1 | GT | rs75822236 /<br>p.R535H | 1:155235002:C:T | NM_000157.4 | Het |
| Nigeria-PD-1 | TT | rs78769774 /<br>p.R87Q | 1:155239933:C:T | NM_000157.4 | Het |
| Nigeria-PD-2 | GT | rs368060 /<br>p.A495P | 1:155235217:C:G | NM_000157.4 | Het |
| Nigeria-PD-3 | GT | rs421016/<br>p.L483P | 1:155235252:A:G | NM_000157.4 | Het |

For the three cohorts, we then plotted the samples with an additional *GBA1* variant against the rest of the homozygous (TT) or heterozygous (GT) rs3115534 samples in their cohort, respectively (Figure 4). Carriers of a damaging coding *GBA1* variant tended to show lower GCase, given that every coding variant resulted in lower expression than the median value except one (TraPCAf-3/p.A495P). No statistical analyses could be performed due to low sample sizes per group.

**Figure 4:**
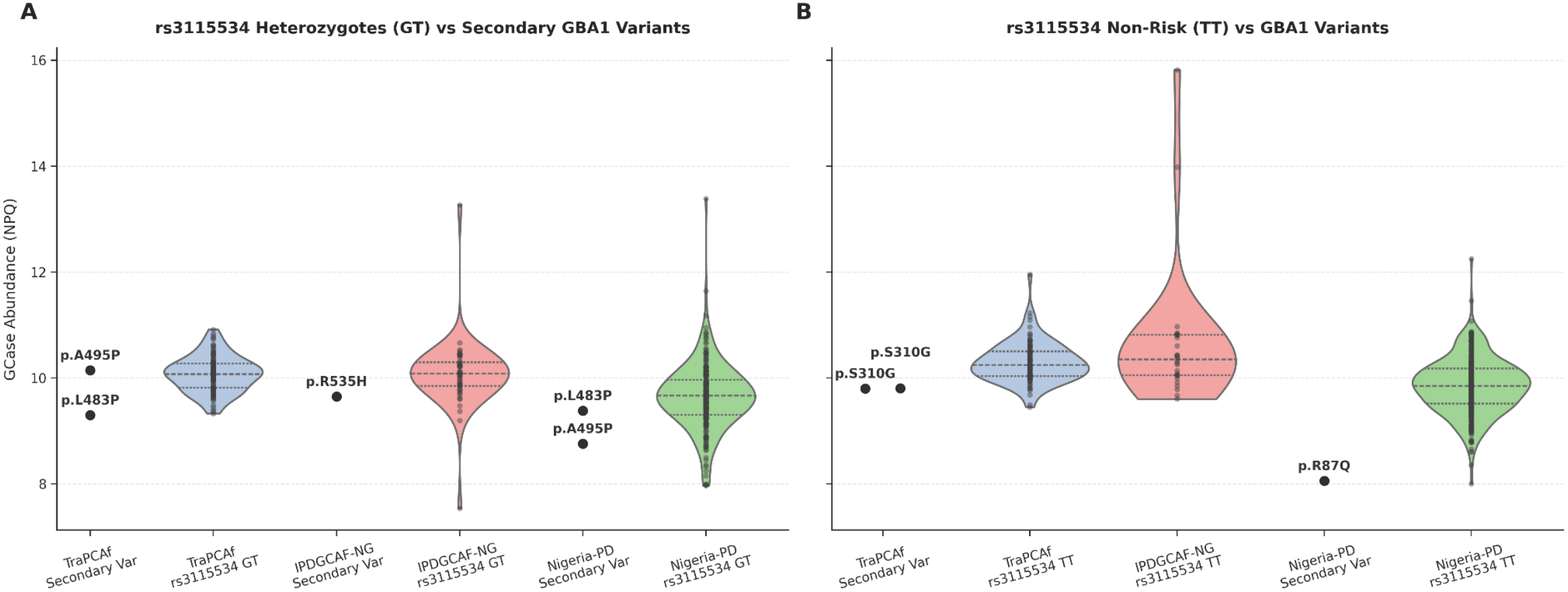
Comparison of GCase abundance of samples with additional *GBA1* variants. Violin plots displaying NPQ of GCase across TraPCAf (blue), IPDGCAF-NG (pink), and Nigeria-PD (green) cohorts. A) Comparison of GCase abundance in individuals carrying secondary coding *GBA1* variants with an rs3115534 heterozygous genotype against the general rs3115534 GT carrier background of each cohort. Labeled secondary variants include p.A495P and p.L483P in TraPCAf, p.R535H in IPDGCAF-NG, and p.L483P and p.A495P in Nigeria-PD. B) Comparison of GCase abundance in individuals harboring a damaging *GBA1* variant with an rs3115534 non-risk homozygous genotype against the respective rs3115534 TT cohort distributions. Highlighted variants include p.S310G in TraPCAf and p.R87Q in Nigeria-PD. Horizontal dashed and dotted lines denote the median and interquartile range of background carriers. Black dots mark individual carriers of specific *GBA1* coding variants.

## Discussion

Here, we report additional data that confirm and expand on prior pQTL effects, showing, with increased sensitivity, that the proposed transcriptomic splicing defect directly translates into measurable, dose-dependent changes in systemic GBA1 protein expression.

The discovery of the *GBA1* rs3115534 variant highlighted the necessity of diverse genetic representation in PD research ^12^, and the subsequent identification of its splicing-disrupting mechanism ^14^ provided a molecular rationale for its pathogenicity. Previous proteomic screens provided initial evidence linking rs3115534 with decreased protein expression ^15^, and Álvarez Jerez et al.^14^ replicated these findings using plasma proteomics and GCase activity assays. However, a valid estimate of an exact protein reduction remains unclear. Our current findings more accurately bridge the gap between this genetic variant, the transcriptomic disease mechanism, and its proteomic consequence.

Using the highly sensitive NULISA platform with the Neuro220 panel, we successfully replicated the pQTL effect of rs3115534. We found that each rs3115534-G allele was associated with an approximately 12% reduction in circulating GCase (95% CI 9.3-14.8%) across three West African cohorts (TraPCAf, IPDGCAF-NG and Nigeria-PD). This is consistent with the intronic branchpoint disruption and intron 8 retention described previously ^14^ lowering GCase protein levels, supporting a loss-of-function mechanism. The aberrant transcript may be degraded by nonsense-mediated decay before translation, or translated into an unstable protein that is rapidly degraded; the current plasma measurements cannot distinguish between these possibilities. Notably, even in GG homozygotes, in whom plasma GCase was the most reduced, we observed no Gaucher disease features. This supports the view that rs3115534-G is a PD risk variant rather than a Gaucher disease allele.

Validating rs3115534 as a measurable pQTL has translational value. As clinical trials of *GBA1*-targeted therapies accelerate, robust biomarkers are needed to measure target engagement. Our findings show that NULISA can reliably detect genotype-related differences in plasma GCase, supporting its use as a scalable biomarker tool. Although the per-allele reduction is modest relative to the variation between individuals, plasma GCase could help stratify participants and monitor treatment response, particularly in African-ancestry populations, where rs3115534 is common. Future studies including GCase activity, CSF and longitudinal measurements will be important to establish its clinical utility.

While the systemic pQTL effect is clear in plasma and we now have a more accurate estimate as to the extent of the protein reduction, this study has several limitations. First, GCase was measured on a single proteomic platform, without orthogonal validation in these samples such as enzyme activity or a second immunoassay. However, the direction of effect agrees with previous Olink proteomic and GCase activity data^14,15^. Second, the size of the effect varied between cohorts, mainly because of a larger estimate in IPDGCAF-NG, which was also the smallest cohort and consisted largely of PD cases. Third, we did not adjust for genetic principal components, although all participants were of Nigerian ancestry and recruited at a single site. Fourth, the cross-sectional plasma design does not show how GCase levels change over time or with disease progression, or whether plasma levels reflect levels in the brain. Further work in brain tissue and brain-relevant cell types, for example derived from induced pluripotent stem cells, is needed. Finally, with array and short-read sequencing data we could not determine whether rs3115534 and the secondary GBA1 variants lie on the same allele (in cis) or on opposite alleles (in trans). Long-read sequencing of these samples would allow the variants to be phased.

In conclusion, our data establish the *GBA1* rs3115534 risk variant as a reproducible pQTL in three Nigerian cohorts, linking genetic risk, aberrant splicing and reduced plasma GCase in African-ancestry PD. To our knowledge, this is the first application of the NULISA Neuro220 panel to *GBA1*. The assay showed high detectability and low technical variability, and it could be used to assess how other *GBA1* variants affect GCase levels, with potential for biomarker development and treatment monitoring in clinical trials.

## Supporting information

Key Resource Table

## Author contributions

Conceptualization: A.B.S, C.B, R.W, H.H, H.R.M, N.U.O

Experiments were performed by: T.M.M, O.O.O, R.M, N.J.A, N.U.O

Data was analyzed by: P.A.J, M.E, M.B.M, K.L, L.M.L, H.L

Writing (original draft): P.A.J, M.E, M.B.M, L.M.L, C.B, N.U.O

Writing (review and editing): T.M.M, O.O.O, R.M. H.R.M, A.B.S, R.W, K.V.K.J, H.H, N.J.A, C.B, N.U.O

## Competing interests

H.R.M. is employed by UCL. He reports paid consultancy from Arvinas, Aprinoia, Skyhawk, IONIS, AI Therapeutics, Neuron23, LifeArc and Novartis; lecture fees/honoraria from the Movement Disorders Society, Bial and Calico; and research grants from Parkinson’s UK, Cure Parkinson’s Trust, PSP Association, Medical Research Council, Michael J Fox Foundation and NIHR. All other authors declare no competing interests.

## Code Availability

All code generated for this article, and the identifiers for all software programs and packages used, are available on GitHub [https://github.com/GP2code/NULISA-AFR-GBA1-rs3115534] and were given a persistent identifier via Zenodo [DOI 10.5281/zenodo.25257373].

## Data Availability

Data used in the preparation of this article were obtained from the Global Parkinson’s Genetics Program (GP2; https://gp2.org). Specifically, we used data from the GP2 release 13 (10.5281/zenodo.24689857). GP2 data can be requested through AMP PD (https://amp-pd.org). Proteomic data will be available upon publication.

### Funding agencies

GP2 is funded by the Aligning Science Across Parkinson’s (ASAP) initiative and implemented by The Michael J. Fox Foundation for Parkinson’s Research (MJFF) (https://gp2.org). This research was funded in part by Aligning Science Across Parkinson’s MJFF-026403 and MJFF-024547 through The Michael J. Fox Foundation for Parkinson’s Research (MJFF). TraPCAf was funded by the NIHR (NIHR133391) using UK international development funding from the UK Government to support global health research. The views expressed in this publication are those of the author(s) and not necessarily those of the NIHR or the UK Government. H.H. is supported by Parkinson’s UK; the UK Dementia Research Institute (award number UKDRI-9201) through UK DRI Ltd, principally funded by the Medical Research Council (MRC); the Wellcome Trust (221951/Z/20/Z); the MRC; and the MSA Trust. N.U.O. receives institutional research grant support for Parkinson’s disease research from the NIHR (TraPCAf) and MJFF.

## Acknowledgments

This project was supported as part of the Global Parkinson’s Genetics Program (GP2) (https://gp2.org), a research program of Aligning Science Across Parkinson’s (ASAP) (https://ror.org/03zj4c476). ASAP is managed by the Coalition for Aligning Science (CAS) (https://ror.org/00rf4ez40). The Michael J. Fox Foundation for Parkinson’s Research (MJFF) (https://ror.org/03arq3225) is the funding and strategic partner. For the purpose of open access, the authors have applied a CC BY 4.0 public copyright license to all Author Accepted Manuscripts arising from this submission. For a complete list of GP2 members, see https://doi.org/10.5281/zenodo.7904831.

## Notes

### Clinical Protocols

https://dx.doi.org/10.17504/protocols.io.2bvjrokn5lk5/v1

### Author Declarations

All cohorts recruited to GP2 underwent a thorough review of the consent forms, ensuring that each contributing study abides by the ethics guidelines set by their institutional review boards and that all participants gave informed consent for inclusion in both their initial cohorts and subsequent studies within local legal constraints. Data used in the preparation of this article were obtained from the Global Parkinson's Genetics Program (GP2; https://gp2.org). GP2 data can be requested through AMP PD (https://amp-pd.org).

## References

1. Blauwendraat, C., Nalls, M. A. & Singleton, A. B. The genetic architecture of Parkinson’s disease. Lancet Neurol 19, 170–178 (2020).

2. Nalls, M. A. et al. Identification of novel risk loci, causal insights, and heritable risk for Parkinson’s disease: a meta-analysis of genome-wide association studies. Lancet Neurol 18, 1091–1102 (2019).

3. Sidransky, E. et al. Multicenter analysis of glucocerebrosidase mutations in Parkinson’s disease. N Engl J Med 361, 1651–1661 (2009).

4. Do, J., McKinney, C., Sharma, P. & Sidransky, E. Glucocerebrosidase and its relevance to Parkinson disease. Mol Neurodegener 14, 36 (2019).

5. Duran, R. et al. The glucocerobrosidase E326K variant predisposes to Parkinson’s disease, but does not cause Gaucher’s disease. Mov Disord 28, 232–236 (2013).

6. Leonard, H. L. & Global Parkinson’s Genetics Program (GP2). Novel Parkinson’s Disease Genetic Risk Factors Within and Across European Populations. medRxiv (2025) doi:10.1101/2025.03.14.24319455.

7. Mallett, V. et al. GBA p.T369M substitution in Parkinson disease: Polymorphism or association? A meta-analysis. Neurol Genet 2, e104 (2016).

8. Alcalay, R. N. et al. Glucocerebrosidase activity in Parkinson’s disease with and without GBA mutations. Brain 138, 2648–2658 (2015).

9. Bandres-Ciga, S., Diez-Fairen, M., Kim, J. J. & Singleton, A. B. Genetics of Parkinson’s disease: An introspection of its journey towards precision medicine. Neurobiol Dis 137, 104782 (2020).

10. Lorenzo-Betancor, O. et al. Parkinson’s Disease Gene Screening in Familial Cases from Central and South America. Mov Disord 39, 1843–1855 (2024).

11. Lange, L. M. et al. Parkinson’s disease genetics across diverse ancestries: an observational genetic study of causal and risk variants with translational implications. Lancet Neurol 25, 741–754 (2026).

12. Rizig, M. et al. Identification of genetic risk loci and causal insights associated with Parkinson’s disease in African and African admixed populations: a genome-wide association study. Lancet Neurol 22, 1015–1025 (2023).

13. Okubadejo, N. et al. Insights Into Parkinson’s Disease Genetics in African Populations: Expanded GWAS Identifies Ancestry-Specific and Cross-Population Risk Loci. medRxiv 2026.03.01.26347367 (2026) doi:10.64898/2026.03.01.26347367.

14. Álvarez Jerez, P. et al. African ancestry neurodegeneration risk variant disrupts an intronic branchpoint in GBA1. Nat Struct Mol Biol 31, 1955–1963 (2024).

15. Surapaneni, A. et al. Identification of 969 protein quantitative trait loci in an African American population with kidney disease attributed to hypertension. Kidney Int 102, 1167–1177 (2022).

16. Walker, R. et al. Transforming Parkinson’s Care in Africa (TraPCAf): protocol for a multimethodology National Institute for Health and Care Research Global Health Research Group project. BMC Neurology 23, 373 (2023).

17. Bandres-Ciga, S. et al. NeuroBooster Array: A Genome-Wide Genotyping Platform to Study Neurological Disorders Across Diverse Populations. Mov Disord 39, 2039–2048 (2024).

18. Vitale, D. et al. GenoTools: an open-source Python package for efficient genotype data quality control and analysis. G3 (Bethesda) 15, (2025).

19. Taliun, D. et al. Sequencing of 53,831 diverse genomes from the NHLBI TOPMed Program. Nature 590, 290–299 (2021).

20. Das, S. et al. Next-generation genotype imputation service and methods. Nat Genet 48, 1284–1287 (2016).

21. Behera, S. et al. Comprehensive genome analysis and variant detection at scale using DRAGEN. Nat Biotechnol 43, 1177–1191 (2025).

22. 1000 Genomes Project Consortium et al. A global reference for human genetic variation. Nature 526, 68–74 (2015).

23. Siva, N. 1000 Genomes project. Nat Biotechnol 26, 256 (2008).

24. Bray, S. M. et al. Signatures of founder effects, admixture, and selection in the Ashkenazi Jewish population. Proc Natl Acad Sci U S A 107, 16222–16227 (2010).

25. Galvelis, K. G. et al. PD GENEration: An International Parkinson’s Disease Genetic Research Study. medRxiv (2026) doi:10.64898/2026.05.20.26353696.

26. Cook, L. et al. Parkinson’s disease variant detection and disclosure: PD GENEration, a North American study. Brain 147, 2668–2679 (2024).

27. NULISAseqR User Guide. https://nulisaseqr.alamarbio.com/user-guide/.

28. Van Rossum, G. & Drake, F. L. Python 3 Reference Manual. (CreateSpace, Scotts Valley, CA, 2009).

29. Waskom, M. L. seaborn: statistical data visualization. Journal of Open Source Software 6, 3021 (2021).

30. Harris, C. R. et al. Array programming with NumPy. Nature 585, 357–362 (2020).

31. Virtanen, P. et al. SciPy 1.0: fundamental algorithms for scientific computing in Python. Nature Methods 17, 261–272 (2020).

32. Hunter, J. D. Matplotlib: A 2D Graphics Environment. Comput. Sci. Eng. 9, 90–95 (2007).

33. Seabold, S. & Perktold, J. Statsmodels: Econometric and Statistical Modeling with Python. SciPy 2010 https://doi.org/10.25080/Majora-92bf1922-011 (2010) doi:10.25080/Majora-92bf1922-011.

