## Supplementary figures and images for "NULISA proteomics confirms *GBA1* rs3115534 as an African ancestry protein quantitative trait locus"

### Supplementary Figure 1

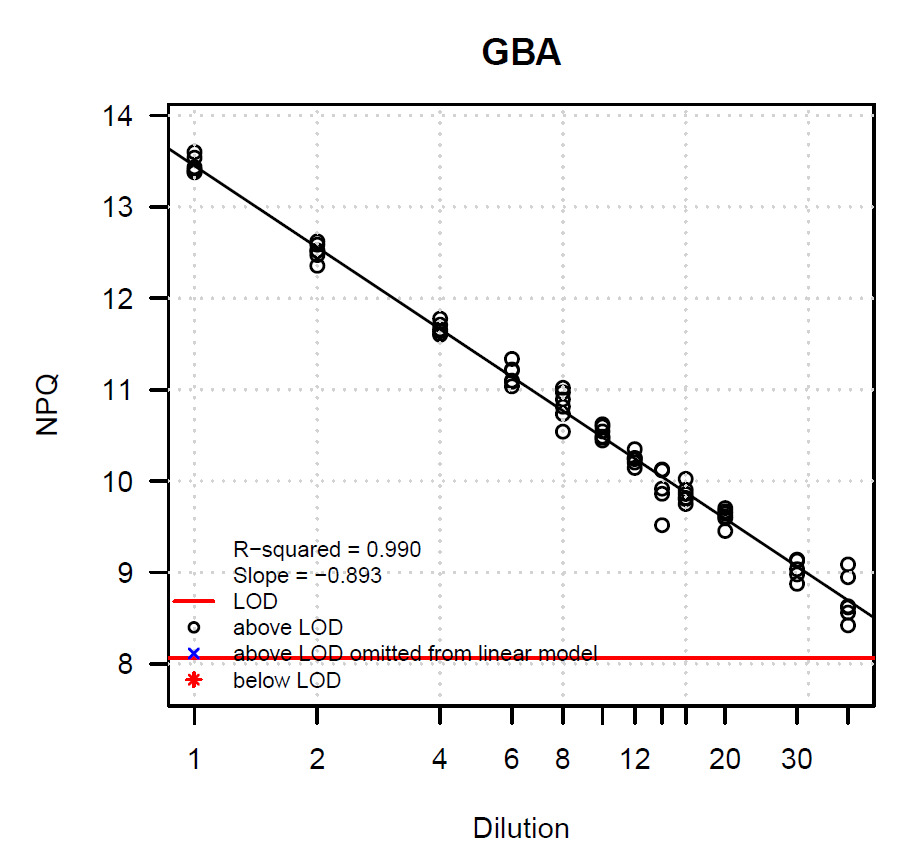

### Supplementary Figure 2

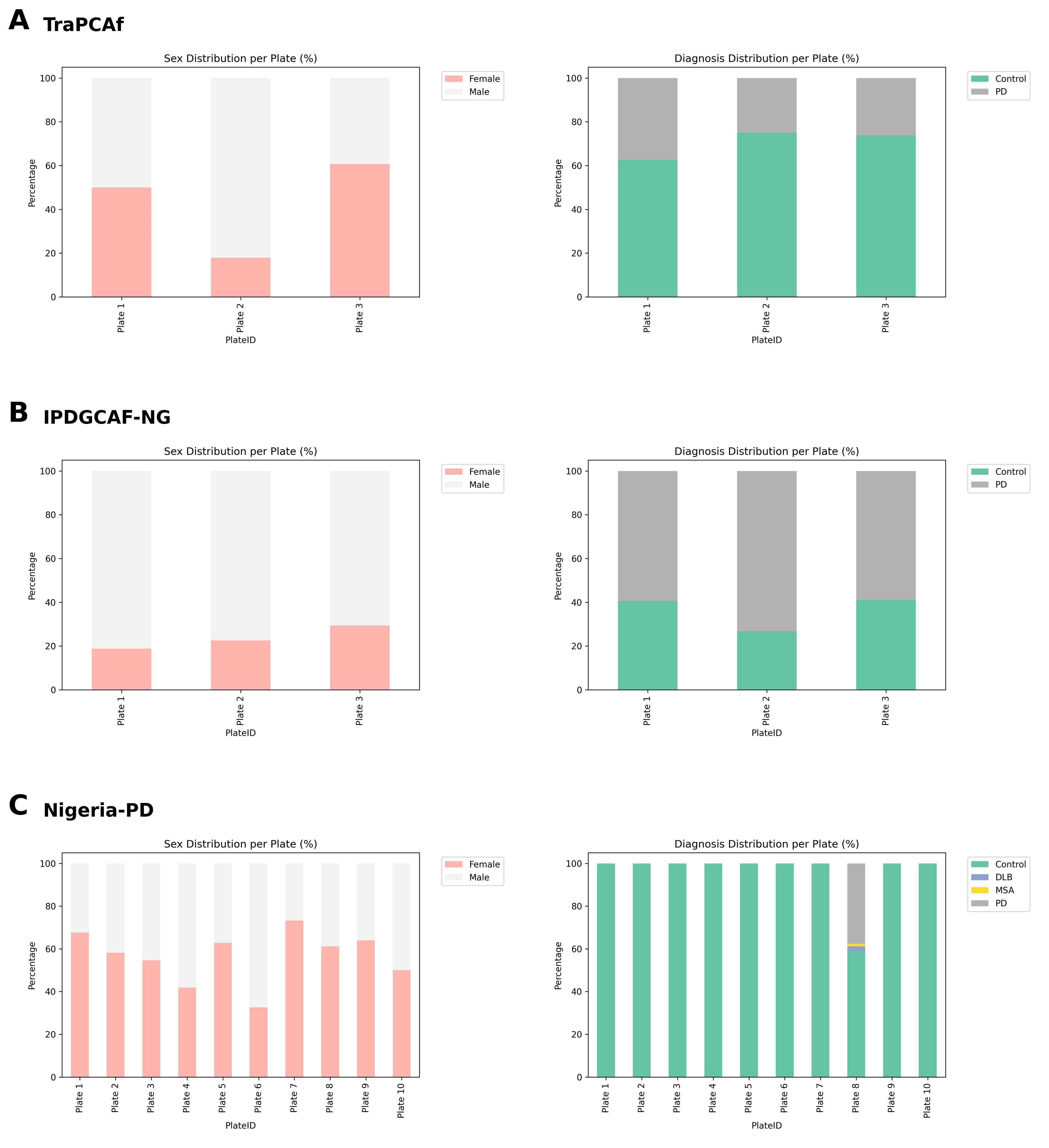

### Supplementary Figure 3

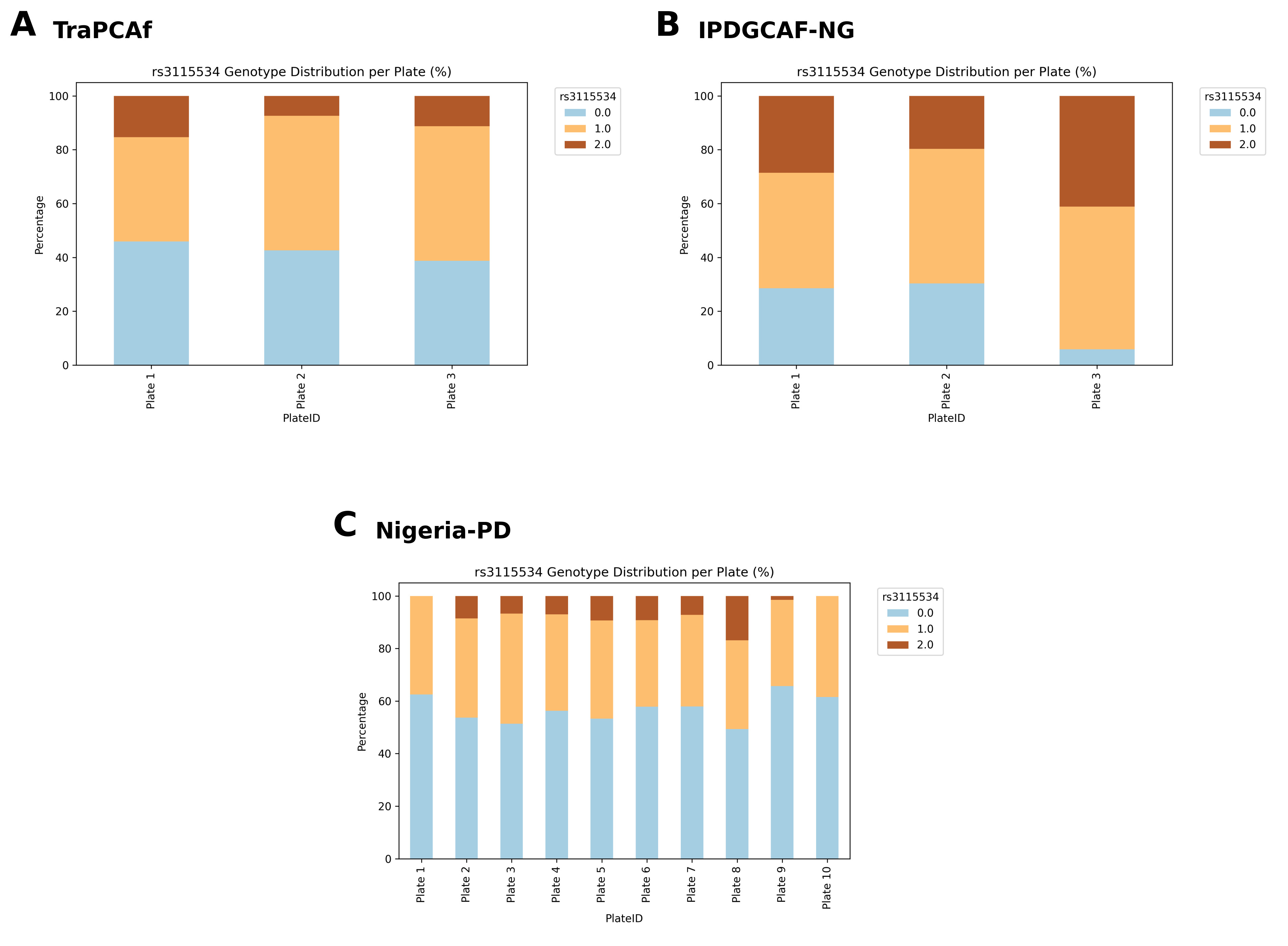

### Supplementary Figure 4

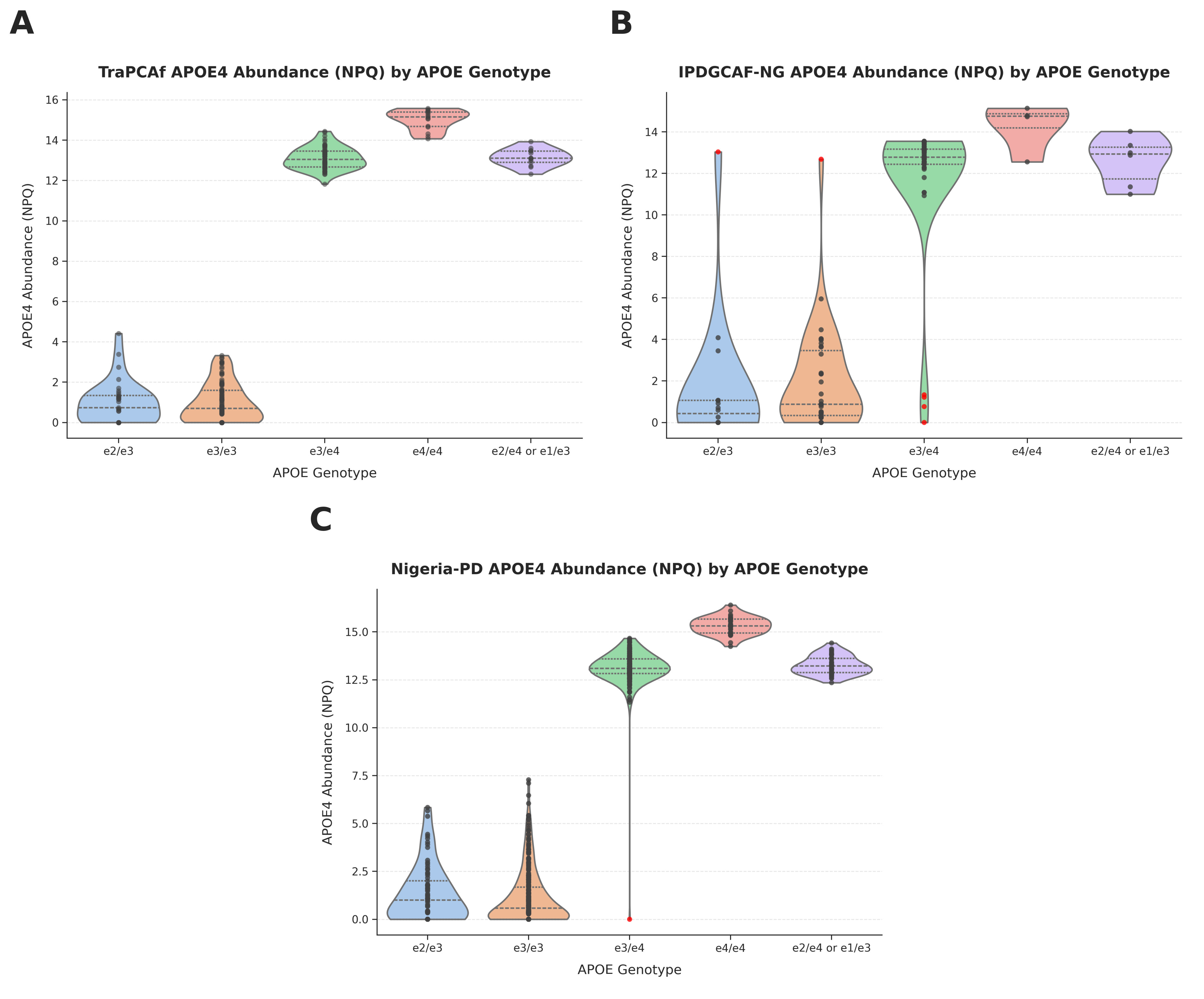

### Supplementary Figure 5

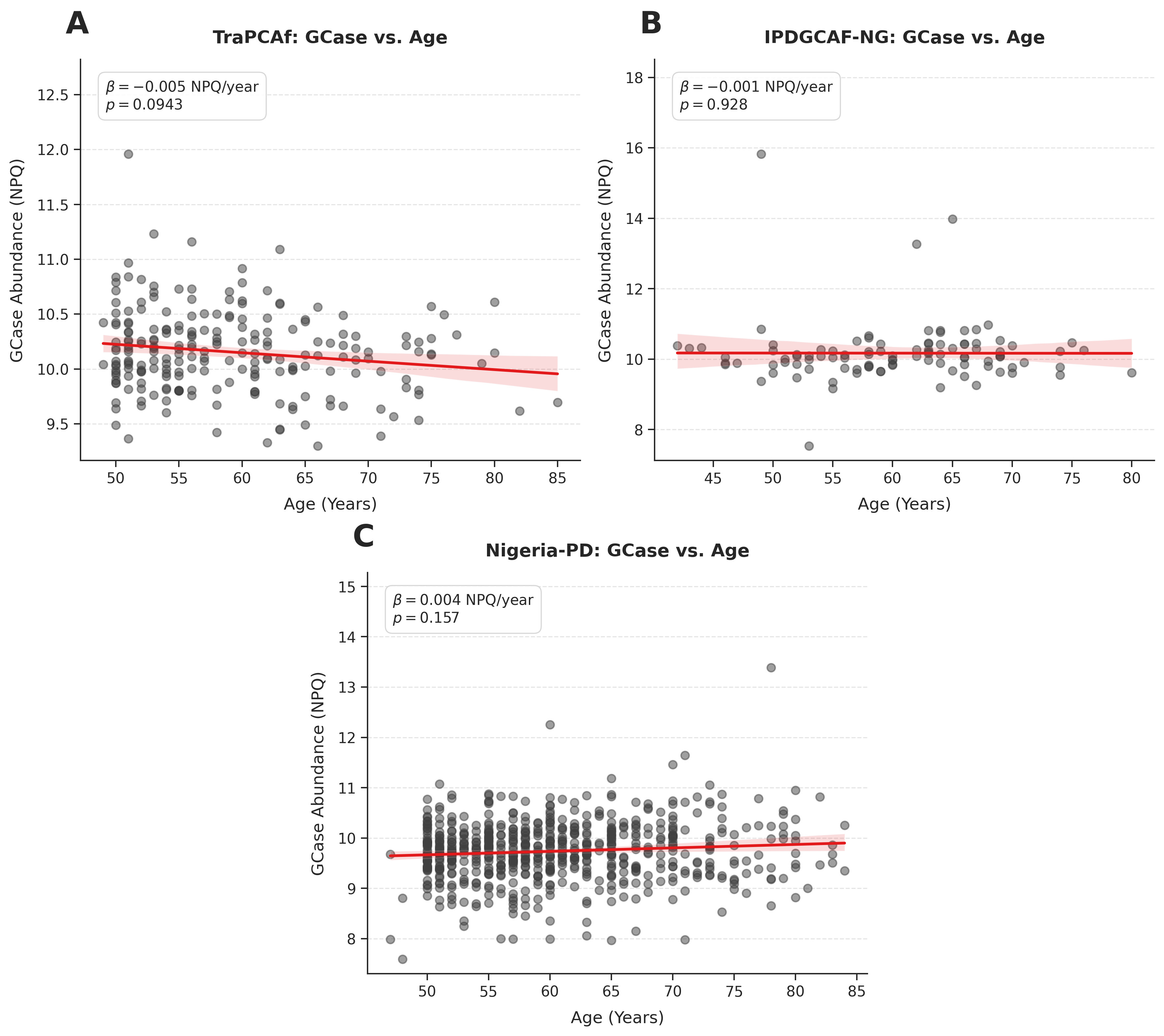

### Supplementary Figure 6

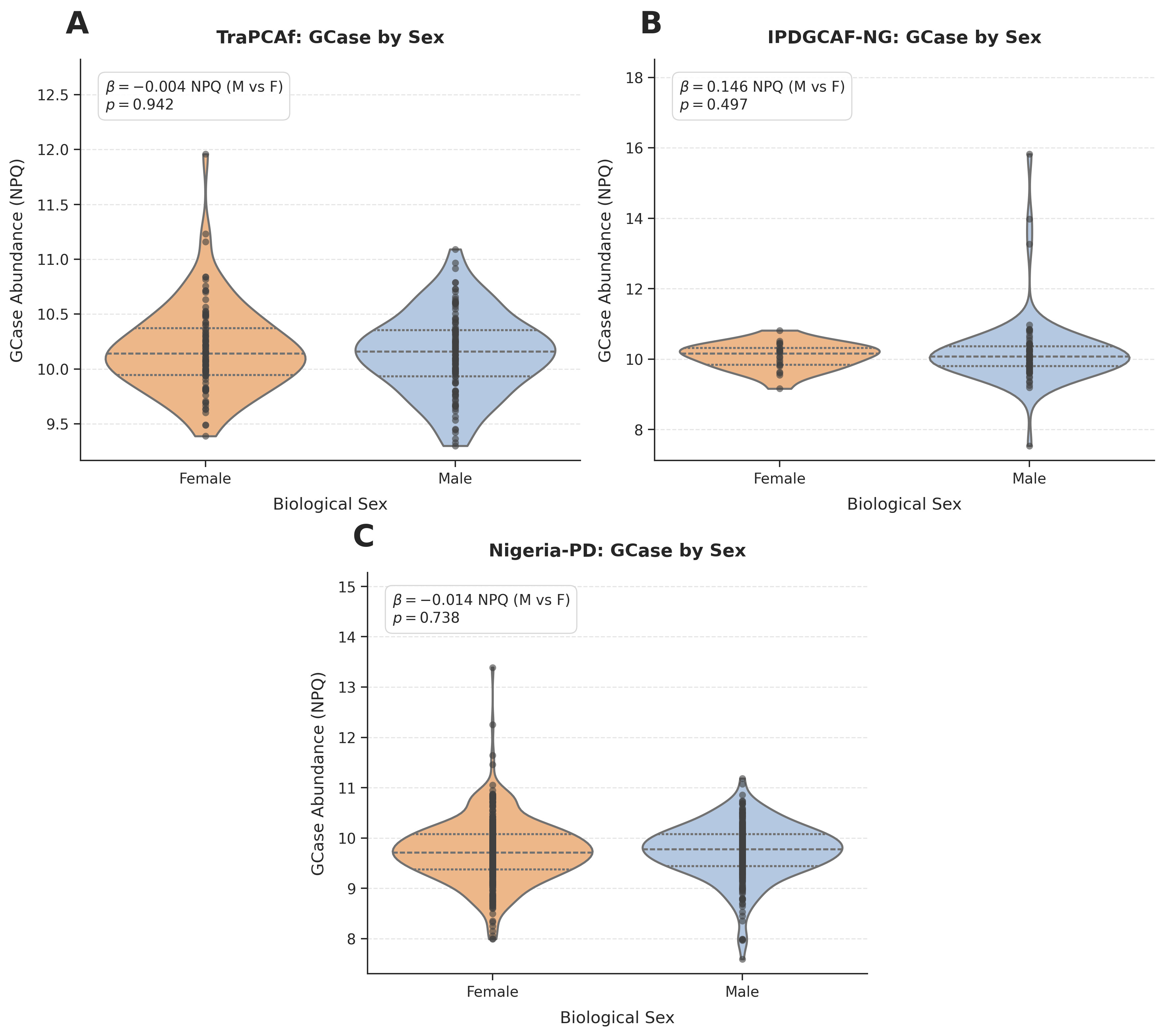
